# A Multi-Centre HIV Viral Load and Early Infant Diagnosis Testing Performance Comparison Across Four Nigerian Molecular Laboratories 2019–2025

**DOI:** 10.64898/2026.12.26.26371509

**Authors:** Ughweroghene Kingston Omo-Emmanuel, Timothy Nathaniel Yakubu, Feyisayo Ebenezer Jegede, Blessing Airiagbonbu, Omolara Emmanuel, Laide Badmus, Muhammad Mubarak, Bashorun Adebobola

**Author notes:** Corresponding author: Dr Ughweroghene Kingston Omo-Emmanuel, and Niger Delta Institute for Emerging and Re-Emerging Infectious Diseases, Federal University Otuoke, Bayelsa State, Nigeria.

## Abstract

**Background:** HIV viral load (VL) monitoring and early infant diagnosis (EID) are essential for HIV epidemic control. However, variations in laboratory network performance may compromise timely diagnosis and treatment monitoring. This study compared VL and EID testing performance across four PEPFAR-supported molecular laboratory networks representing four geopolitical zones in Nigeria.

**Methods:** A retrospective multicentre analysis of Laboratory Information Management System (LIMS) data collected between April 2019 and June 2025 was conducted across four laboratories: University of Uyo Teaching Hospital (UUTH), Chukwuemeka Odumegwu Ojukwu University Teaching Hospital (COOUTH), Nigerian Institute of Medical Research (NIMR), and Federal Medical Centre Jalingo (FMCJAL). Harmonized datasets were analyzed to assess testing volumes, turnaround time (TAT), viral suppression, assay failures, and EID testing outcomes. Descriptive statistics, chi-square tests, Kruskal–Wallis tests, and Mann–Whitney U tests were applied, with statistical significance established at p < 0.05.

**Results:** Across 2,188 facility-referral relationships, 3,387,295 VL samples were processed. UUTH recorded the highest testing volume (1,433,528), while FMCJAL recorded the lowest (365,779). Median TAT differed significantly across laboratories (H = 495,580.9; p < 0.001), ranging from 6 days at UUTH and 7 days at COOUTH to 18 days at NIMR and 21 days at FMCJAL. Viral suppression rates varied significantly (χ² = 14,046.0; p < 0.001), ranging from 91.37% at FMCJAL to 95.48% at UUTH. Failed or invalid assay rates ranged from 0.24% at NIMR to 8.08% at UUTH. Site-specific performance challenges included historical TAT disruptions at COOUTH, persistent TAT variability at NIMR, and prolonged TAT at FMCJAL. EID result availability was substantially lower at FMCJAL (35.1%) than at UUTH and NIMR (86.7–92.0%).

**Conclusion:** Significant interlaboratory disparities in VL and EID testing performance persisted despite standardized national guidelines. Turnaround time emerged as a major differentiator of laboratory performance. Strengthening laboratory-specific quality improvement, specimen referral systems, testing efficiency, and data-driven performance monitoring is essential to improve diagnostic timeliness and support Nigeria’s HIV epidemic control targets.

## Introduction

The World Health Organization (WHO) recommended Human immunodeficiency virus (HIV) ribonucleic acid (RNA) viral load (VL) testing as the gold standard for monitoring treatment response of people living with HIV (PLHIV) on antiretroviral therapy (ART), and HIV Early Infant Diagnosis (EID) using HIV DNA polymerase chain reaction (PCR) testing for confirming or excluding HIV infection in HIV-exposed infants. Both are central to the global test-and-treat and UNAIDS 95-95-95: 2030 strategy — that 95% of PLHIV know their status, 95% of those diagnosed are on ART, and 95% of those on ART are virally suppressed [1]. A VL of 1,000 HIV RNA copies per millilitre of plasma or higher is internationally recognized as clinical threshold for virological failure, and EID results returned within four weeks of specimen collection is recommended for timely ART initiation [2].

Nigeria carries one of the largest burdens of HIV in sub-Saharan Africa, but that burden, and the health-system capacity to address it, is unevenly highly distributed across the country’s six geopolitical zones. The 2018 Nigeria HIV/AIDS Indicator and Impact Survey (NAIIS) documented adult HIV prevalence ranging from below 1% in some northern states to above 4–5% in parts of the South-South zone, alongside correspondingly wide variation in treatment-cascade performance. For instance, the South-East zone, had achieved viral suppression in only around half of PLHIV at the time of the survey [3], while the North-East zone faced the additional burden of a prolonged insurgency-related humanitarian crisis atop its underlying HIV burden [4]. State-specific studies illustrated this heterogeneity further: a population-based survey found Akwa Ibom State’s adult HIV prevalence to be the highest in Nigeria [5]; a retrospective Anambra State study found a 20.0% TB/HIV coinfection prevalence among TB patients, illustrating the layered clinical burden facing South-East HIV programmes [6]; Lagos State, despite prevalence closer to the national average, carries Nigeria’s largest absolute PLHIV population by virtue of its population size [7]; and a Bayesian predictive modelling study placed Taraba State, in the North-East, among Nigeria’s five highest-prevalence states [8].

Despite this shared national architecture and common WHO-aligned testing protocols, individual hub molecular laboratories operate under different local conditions — population density, transport infrastructure, security context, staffing, and epidemiological case-mix — that plausibly shape testing performance in ways not captured by national-level reporting alone. Nigeria’s PEPFAR-supported VL and EID testing network was built on a hub-and-spoke architecture; PCR-capable national network of laboratories serves wide catchments of lower-level referring facilities [9]. A national quality-assurance assessment of Nigerian HIV testing services found that only 4.1% of HIV-exposed infants nationally received EID results within the appropriate timeframe [10], while a large cross-sectional analysis of over half a million Nigerian ART patients found viral non-suppression to be significantly associated with demographic and facility-level factors that plausibly vary by region [11]. These national aggregates, while valuable, cannot by themselves reveal whether performance gaps are broadly uniform across the country or concentrated at specific laboratories or in specific zones — a distinction with direct implications for how quality-improvement resources should be targeted.

To the best of our knowledge, no published study has systematically compared the programmatic performance of HIV viral load (VL) and early infant diagnosis (EID) testing across multiple Nigerian reference laboratories using a harmonized analytical framework applied to routinely collected Laboratory Information Management System (LIMS) data. Building on four preceding laboratory-specific analyses conducted within the same programme of work, this study presents an integrated, multicentre assessment of HIV diagnostic laboratory performance across four major reference laboratories: the University of Uyo Teaching Hospital (UUTH), Akwa Ibom State, South-South Nigeria; Chukwuemeka Odumegwu Ojukwu University Teaching Hospital (COOUTH), Anambra State, South-East Nigeria; the Nigerian Institute of Medical Research (NIMR), Lagos State, South-West Nigeria; and the Federal Medical Centre, Jalingo (FMCJAL), Taraba State, North-East Nigeria. By consolidating laboratory-level datasets and applying standardized data-cleaning procedures, outcome definitions, and statistical analytical methods, the study enables direct and methodologically consistent comparisons of laboratory performance across geographically and operationally diverse settings.

Collectively, these laboratories represent four of Nigeria’s six geopolitical zones and serve populations with varying demographic, geographic, infrastructural, and health-system characteristics. Their operational contexts range from high-volume urban testing networks in Lagos to geographically dispersed service delivery networks in the North-East, where logistical constraints, insecurity, and healthcare access challenges may influence specimen referral and laboratory service delivery. This diversity provides an opportunity to examine variations in laboratory network functionality, diagnostic efficiency, and testing outcomes within a common national HIV programme framework, while identifying contextual factors that may contribute to observed differences in performance.

The study aimed to: (i) compare laboratory network coverage, testing cascade performance, turnaround times, and VL and EID testing outcomes across participating laboratories using standardized performance indicators and appropriate statistical methods; (ii) characterize site-specific performance patterns and explore potential contextual and operational factors associated with observed variations; and (iii) translate the comparative findings into evidence-informed, actionable recommendations for strengthening laboratory quality management, specimen referral systems, diagnostic efficiency, and service delivery. By providing a harmonized, multicentre assessment of routinely collected laboratory data, this study seeks to generate operational evidence to inform targeted quality improvement interventions, optimize laboratory network performance, and strengthen Nigeria’s decentralized HIV diagnostic and monitoring systems.

## Materials and Methods

### Study Design and Setting

This was a retrospective and analytical multi-centre cross-sectional study of routinely collected programmatic HIV VL and EID testing data from four PCR-based hub molecular laboratories in Nigeria: UUTH Testing Laboratory, Akwa Ibom State (South-South zone); COOUTH Testing Laboratory, Anambra State (South-East zone); NIMR Testing Laboratory, Lagos State (South-West zone); and FMCJAL Testing Laboratory, Taraba State (North-East zone). Each laboratory receives HIV VL and, at three of the four sites, EID samples referred from a network of primary, secondary, and tertiary health facilities within and beyond its home state, as part of Nigeria’s decentralized, hub-and-spoke HIV testing architecture.

### Data Management

#### Data Abstraction and Cleaning

At each site, two de-identified VL LIMS extracts — a primary extract (predominantly 2022–2025 coverage) and a supplementary extract (predominantly pre-2023 coverage, obtained to fill early-period gaps) — were linked using an identical date-based deduplication rule: all primary-extract records were retained in full, and supplementary-extract records were added only for the period before 1 January 2023, since each site’s primary extract was independently confirmed to provide robust coverage from that date onward. This approach was adopted, rather than identifier-based matching, because the nominal sample/laboratory identifier was found not to be strictly unique within any of the four primary extracts. At each site, a direct identifier-overlap check confirmed that most supplementary-extract records dated on or after 1 January 2023 already matched primary-extract records, supporting the validity of the date-based approach (Table 1).

**Table 1.** Data source summary.

| **Site (zone)** | **Primary extract (n)** | **Supplementary extract (n)** | **Final VL dataset (n)** |
|---|---|---|---|
| UUTH (South-South) | 1,032,462 | 450,017 | 1,433,528 |
| COOUTH (South-East) | 595,266 | 20,286 | 615,161 |
| NIMR (South-West) | 533,516 | 468,915 | 972,827 |
| FMCJAL (North-East) | 292,107 | 86,539 | 365,779 |
| Total | 2,453,351 | 1,025,757 | 3,387,295 |

A separate, distinctly structured EID LIMS extract was obtained for each site. Three sites (UUTH, 2,815 records, January 2021–March 2023; NIMR, 7,899 records, January 2018–October 2021; FMCJAL, 673 records, predominantly 2022) yielded EID datasets of sufficient size for analysis. The data abstracted was cleaned and harmonized on excel spreadsheet. The harmonized HIV VL testing data from all four reference laboratories were analysed alongside EID testing data from three laboratories (UUTH, NIMR, and FMCJAL). The EID data from COOUTH were excluded due to data insufficiency and completeness.

#### Study Variables

For VL testing, the following variables were derived and analyzed at each site, then compared across sites using identical definitions: number of unique referring facilities and states; facilities per state; facility level (primary, secondary, tertiary); sample volume per facility; sample receipt and testing cascade (testable, result-available, approved); sample rejection; turnaround time (TAT); viral load outcome (suppressed ≤ 1,000 copies/mL vs. unsuppressed > 1,000 copies/mL) and failed/invalid assay runs, by year, facility level, state, sex, and age group; sample type distribution; demographic profile; and testing-operator workload proxy. For EID testing, the following variables were analyzed at each reporting site: sample receipt and testing cascade, turnaround time, sample type distribution, failed/invalid (or, where applicable, indeterminate) assay runs, result validation and approval, and year-to-year comparison.

### Statistical Analysis

Data were processed and analyzed in Python (version 3.12.3) using the pandas (3.0.6), NumPy (2.5.4), and SciPy (1.18.1) libraries. Pearson’s chi-square (scipy.stats.chi2_contingency), Kruskal–Wallis (kruskal) and Mann–Whitney U (mannwhitneyu) tests were used. Descriptive statistics (frequencies, percentages, medians, interquartile ranges [IQR], means, and standard deviations) were used to summarize network reach, cascade performance, TAT, and testing outcomes at each site and, where appropriate, pooled across sites. Because TAT and sample-volume distributions were right-skewed at every site, medians and IQRs are reported as the primary summary statistics. In addition to the within-site associations reported in the four constituent site-level analyses, this manuscript reports formal cross-site comparisons: differences in VL outcome distribution across sites were tested using Pearson’s chi-square test of independence with site as the grouping variable; differences in TAT across sites were tested using the Kruskal–Wallis H test. A two-sided α of 0.05 was used to define statistical significance throughout. Because this is a comparison of four purposively selected reference laboratories rather than a random sample of Nigerian laboratories, cross-site statistical tests are used descriptively, to characterize the magnitude and significance of observed differences between these specific four sites, rather than to support inference to a broader population of Nigerian laboratories.

### Ethical Considerations

This study used de-identified, aggregate programmatic laboratory data extracted from the National LIMS for routine quality-improvement and reporting purposes; no direct patient identifiers were used in analyses. This study falls within the category of public health surveillance and quality-improvement activity that is customarily exempt from formal human-subjects ethical review under standard Nigerian and international research-ethics frameworks; no additional institutional approval was therefore required for this analysis. However, administrative approval was obtained from NASCP.

## Results

### Network Reach Across Four Laboratories

The four reference laboratories varied substantially in scale and geographic reach (Table 2). NIMR was the most geographically dispersed, spanning 781 facilities across 24 states, while FMCJAL’s was the most geographically concentrated, spanning 125 facilities across 7 states. UUTH processed the largest total sample volume (1,433,528) despite a mid-sized facility count (568), reflecting a catchment of comparatively high-throughput facilities, while COOUTH’s network, though the second largest by facility count (714), processed a smaller total volume (615,161), indicative of a larger number of lower-volume referring sites. Every network was dominated by two adjoining states: Akwa Ibom/Cross River at UUTH (96.2% of samples combined), Enugu/Delta at COOUTH (59.3%), Lagos/Edo at NIMR (79.3%), and Adamawa/Taraba at FMCJAL (91.6%).

**Table 2.** Network reach comparison across four Nigerian HIV reference laboratories, 2019–2025.

| **Indicator** | **UUTH** | **COOUTH** | **NIMR** | **FMCJAL** |
|---|---|---|---|---|
| Zone | South-South | South-East | South-West | North-East |
| Home state | Akwa Ibom | Anambra | Lagos | Taraba |
| Total VL samples | 1,433,528 | 615,161 | 972,827 | 365,779 |
| Referring facilities (n) | 568 | 714 | 781 | 125 |
| States represented (n) | 11 | 20 | 24 | 7 |
| Primary facilities (%) | 71.8% | 69.5% | 63.1% | 60.0% |
| Secondary facilities (%) | 25.4% | 27.3% | 32.1% | 37.6% |
| Tertiary facilities (%) | 2.8% | 3.2% | 4.7% | 2.4% |
| Top 2 states (% of samples) | Akwa Ibom/Cross River (96.2%) | Enugu/Delta (59.3%) | Lagos/Edo (79.3%) | Adamawa/Taraba (91.6%) |
| Median samples/facility (IQR) | 238 (42–851) | 70 (11–496) | 69 (17–405) | 359 (35–3,505) |
| Analytic period | Sep 2020–Jun 2025 | Aug 2020–Jun 2025 | Apr 2019–Jun 2025 | Jan 2022–Jun 2025 |

Note. Percentages for facility level and top-2-state share are calculated within each site's own dataset. FMCJAL's shorter analytic period (from January 2022) because of no support for LIMS before 2022 reflects negligible pre-2022 sample volume (20 records) at that site, as documented in its site-level analysis.

### Sample Volume per Facility

Median sample volume per facility was highest at FMCJAL (359 samples; IQR 35–3,505) and lowest at NIMR (69; IQR 17–405) and COOUTH (70; IQR 11–496), with UUTH intermediate (238; IQR 42–851). This pattern reflects each laboratory’s distinct facility-mix: FMCJAL’s smaller, more concentrated network of 125 facilities generated a comparable total sample volume to NIMR’s much larger 781-facility network, indicating substantially higher average per-facility throughput at FMCJAL — consistent with its secondary-facility-dominant volume distribution documented in its site-level analysis.

### Sample Receipt and Testing Performance (Cascade) Comparison

All four reference laboratories s demonstrated strong upstream cascade performance, with testable/QC-pass rates at or above 99.70% at every site (Table 3). NIMR achieved the strongest overall cascade completion, with 97.51% of samples yielding a documented result — markedly higher than the 89.99–93.09% range observed at the other three sites — despite also recording the network’s weakest turnaround time (see below), illustrating that result-availability and TAT are not necessarily correlated within a single network. Recorded sample rejection was very low at every site (0.001–0.30%), with UUTH’s 0.30% the highest of the four.

**Table 3.** Sample receipt and testing performance cascade comparison across four Nigerian HIV reference laboratories.

| **Indicator** | **UUTH** | **COOUTH** | **NIMR** | **FMCJAL** |
|---|---|---|---|---|
| Samples received (n) | 1,433,528 | 615,161 | 972,827 | 365,779 |
| Testable / QC-passed (%) | 99.70% | 99.70% | 99.99% | 99.99% |
| Result available (%) | 93.09% | 89.99% | 97.51% | 91.37% |
| Result approved (%) | 98.57% | 96.18% | 96.75% | 95.92% |
| Rejection rate (%) | 0.30% | ~0.00%* | 0.01%* | 0.01%* |

\* Rejection rates at COOUTH, NIMR, and FMCJAL are interpreted as reflecting incomplete acceptance-status data capture rather than genuine near-zero rejection; see each site's original analysis and the Limitations section below.

Across the four reference laboratories, 3,387,295 HIV viral load specimens were received during the study period (Figure 1). UUTH accounted for the largest testing volume (1,433,528; 42.3%), followed by NIMR (972,827; 28.7%), COOUTH (615,161; 18.2%), and FMCJAL (365,779; 10.8%). Specimen testability was consistently high across laboratories (99.70–99.99%). However, result availability varied considerably, ranging from 89.99% at COOUTH to 97.51% at NIMR, representing a 7.52-percentage-point difference. Result approval rates ranged from 95.92% at FMCJAL to 98.57% at UUTH. Specimen rejection rates were generally low, with UUTH recording the highest reported rate (0.30%), compared with approximately 0.00–0.01% at the remaining laboratories.

**Figure 1.**
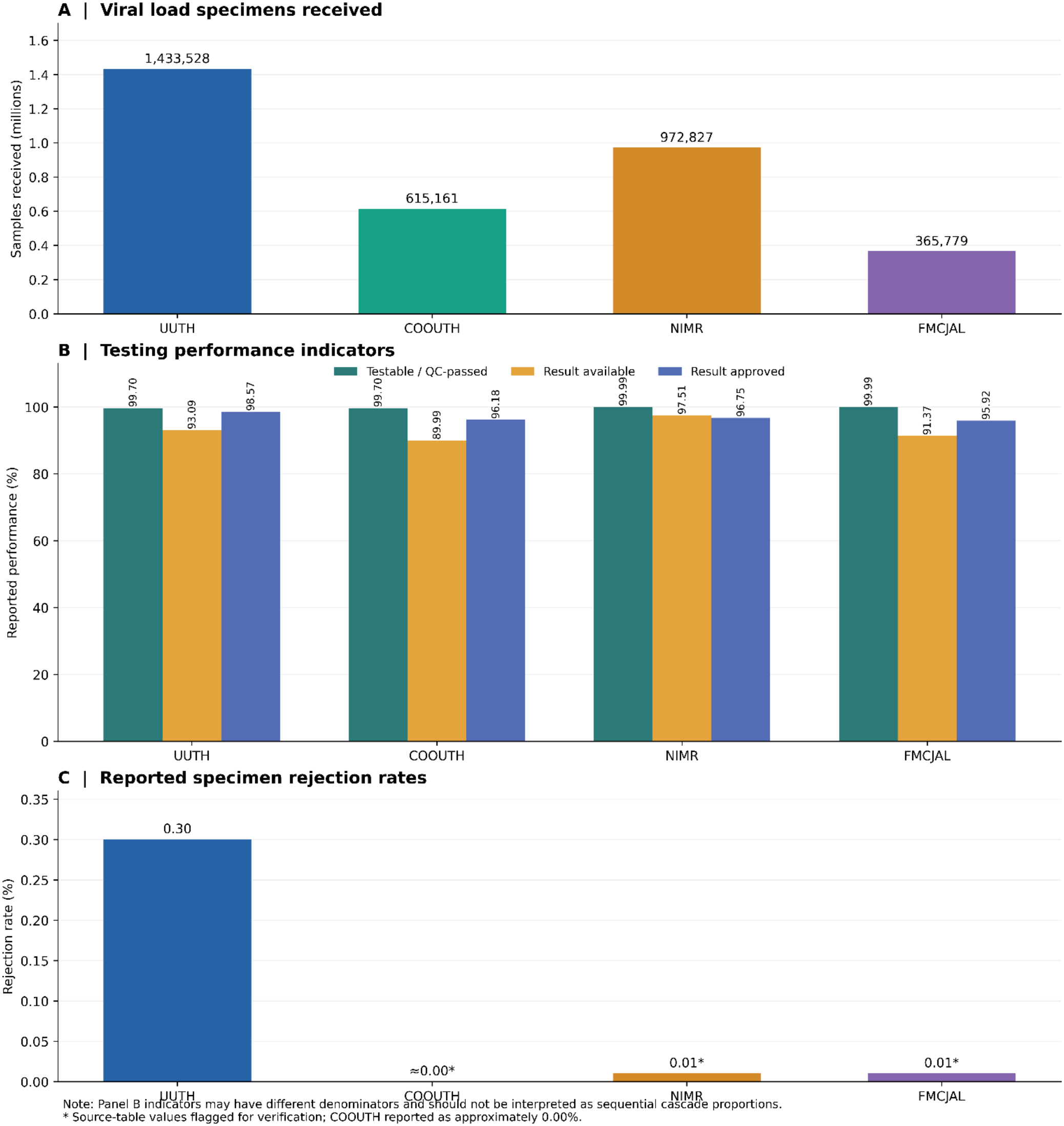
Comparative programmatic HIV viral load testing performance across four reference laboratories in Nigeria, April 2019–June 2025. (A) Total number of viral load specimens received by each laboratory. (B) Comparative laboratory testing performance, including the proportion of specimens meeting testing quality-control requirements, result availability, and result approval. (C) Specimen rejection rates across participating laboratories. UUTH, University of Uyo Teaching Hospital; COOUTH, Chukwuemeka Odumegwu Ojukwu University Teaching Hospital; NIMR, Nigerian Institute of Medical Research; FMCJAL, Federal Medical Centre Jalingo.

### Turnaround Time (TAT) Comparison: The Principal Axis of Cross-Site Variation

Turnaround time varied substantially across the four laboratories (Kruskal–Wallis H = 495,580.9, df = 3, p < 0.001) (Figure 2). UUTH and COOUTH achieved comparable, comparatively fast median TAT (6 and 7 days respectively), with more than half of samples at each site returning a result within 7 days (54.55% and 50.11%). NIMR and FMCJAL, by contrast, recorded median TAT roughly three times longer (18 and 21 days respectively), with fewer than one in five samples returning within 7 days at either site (16.23% and 13.23%). This more-than-three-fold gap between the fastest and slowest laboratories — all operating under the same national VL testing guidelines and WHO-aligned protocols.

**Figure 2.**
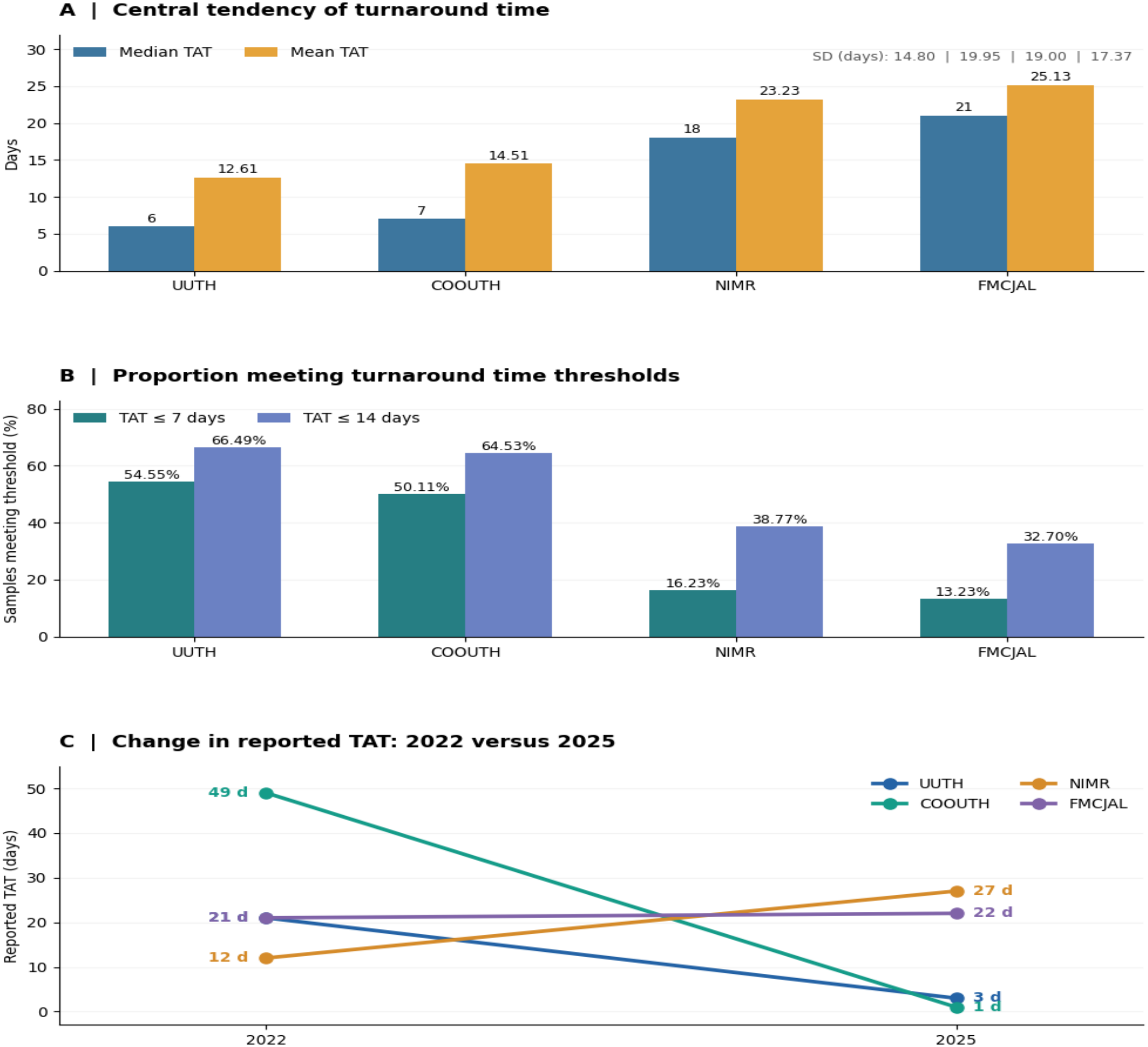
Comparative HIV viral load testing turnaround time across four Nigerian reference laboratories. (A) Median and mean turnaround times, with corresponding standard deviations, across participating laboratories. (B) Proportions of specimens meeting the ≤7-day and ≤14-day turnaround time thresholds. (C) Changes in reported turnaround times between 2022 and 2025. UUTH, University of Uyo Teaching Hospital; COOUTH, Chukwuemeka Odumegwu Ojukwu University Teaching Hospital; NIMR, Nigerian Institute of Medical Research; FMCJAL, Federal Medical Centre Jalingo; TAT, turnaround time; SD, standard deviation. Lines in Panel C connect the reported 2022 and 2025 values and do not represent measured intermediate annual trends. Kruskal–Wallis test for site: H = 495,580.9, p < 0.001. TAT trajectory summarizes each site’s median TAT in its first vs. most recent full analytic year, as documented in each site’s individual analysis; UUTH and COOUTH figures reflect year-over-year medians reported previously, while NIMR’s and FMCJAL’s reflect the persistent absence of a sustained directional trend at those sites UUTH and COOUTH demonstrated substantially shorter turnaround times and higher proportions of results within the specified thresholds than NIMR and FMCJAL. However, the temporal patterns differed, with marked improvements at UUTH and COOUTH, increasing turnaround times at NIMR, and persistently prolonged turnaround times at FMCJAL.

### Viral Load Outcomes Comparison

Viral suppression among valid results differed significantly across the four laboratories (χ2 = 14,046.0, df = 3, p < 0.001), ranging from 91.37% at FMCJAL to 95.48% at UUTH (Table 4). Only UUTH met or exceeded the UNAIDS third ’95” target of 95% viral suppression; the other three sites fell short by 1.6–3.6 percentage points. Failed/invalid assay run rates showed a striking, and notably inverse, relationship to TAT across sites: NIMR, the laboratory with the second-longest median TAT (18 days), recorded by far the lowest failed-run rate (0.24%), while UUTH, the laboratory with the shortest median TAT (6 days), recorded the highest failed-run rate (8.08%).

**Table 4.** Viral load outcome comparison across four Nigerian HIV reference laboratories.

| **Indicator** | **UUTH** | **COOUTH** | **NIMR** | **FMCJAL** |
|---|---|---|---|---|
| Valid VL results (n) | 1,295,027 | 551,650 | 947,455 | 329,480 |
| Suppression rate (%) | 95.48% | 93.77% | 92.11% | 91.37% |
| Unsuppressed (%) | 4.52% | 6.23% | 7.89% | 8.63% |
| Failed/invalid run rate (%) | 8.08% | 6.77% | 0.24% | 3.92% |
| Meets UNAIDS 95% target? | Yes | No (−1.2 pp) | No (−2.9 pp) | No (−3.6 pp) |
| Lowest-suppression age group | 0–14 years (93.40%) | 0–14 years (92.04%) | 15–24 years (89.54%) | 0–14 & 15–24 years (≈ 88%) |

Note. Chi-square test of VL outcome (suppressed vs. unsuppressed) by site: χ2 = 14,046.0, df = 3, p < 0.001. “pp” = percentage points below the UNAIDS 95% target.

### The Age-Suppression Gradient: A Common Theme with Site-Specific Variation

The four reference laboratories showed a statistically significant association between age group and viral suppression, but the specific age band at greatest risk varied meaningfully by site. At UUTH and COOUTH, suppression was lowest among children aged 0–14 years (93.40% and 92.04% respectively). At NIMR, by contrast, suppression was lowest among adolescents and young adults aged 15–24 years (89.54%), below even the 0–14 years group (91.67%). At FMCJAL, both the youngest age bands showed similarly reduced suppression (0–14 years: 88.35%; 15–24 years: 88.08%), essentially indistinguishable from one another and both substantially below adult suppression rates at that site.

### Demographic Profile Comparison

Female predominance among tested individuals was observed at every laboratory, ranging from 60.42% (COOUTH) to 70.21% (FMCJAL). Median age was similar across three sites (33–36 years), with NIMR notably younger at the lower quartile (25th percentile age 13 years, versus 24–28 years at the other three sites), reflecting NIMR’s unusually large pediatric testing share (25.38% of samples aged 0–14 years, compared with 9.89–17.0% at the other sites) and its historical role as a pediatric and PMTCT reference centre.

### Sample Type and Quality Indicator Patterns

Sample type composition told a distinct story at each site. UUTH completed a gradual, multi-year transition from mixed plasma/DBS testing (9.25% DBS in 2020) to an essentially exclusively plasma-based workflow (≤ 0.001% DBS from 2023). NIMR showed a similar, slightly earlier gradual DBS phase-out (7.48% in 2020 to ≤ 0.06% from 2022). COOUTH, by contrast, showed a single-year DBS spike specific to 2021 (31.47% of that year’s samples) with no DBS use before or after — a pattern more consistent with a discrete, time-limited operational factor than a gradual transition. FMCJAL’s sample type was essentially exclusively plasma throughout its entire analytic period, suggesting either an already-completed transition or minimal historical DBS reliance at that site.

### Site-Specific Performance Signatures

The analyses established the magnitude of cross-laboratory differences, each laboratory’s underlying data revealed a distinctive combination of strengths, vulnerabilities, and notable events.

### UUTH (South-South zone)

The fastest and highest-suppression laboratory overall, with the clearest sustained multi-year TAT improvement (21 days in 2020 to 2 days in 2024) and a completed DBS-to-plasma transition. Its principal vulnerabilities were a substantial failed-run rate (8.08%, the highest of the four laboratories) and a single extreme rejection-rate outlier: an out-of-zone Lagos facility (NIMR Clinic, unrelated to the NIMR laboratory network in this study) with a 56.64% rejection rate, plausibly reflecting the added logistical burden of inter-state referral.

### COOUTH (South-East zone)

The laboratory with the most dramatic trajectory: a severe TAT-and-failed-run crisis in 2021–2022 (median TAT peaking at 49 days, individual months exceeding 100 days) followed by a sharp, sustained recovery to a median of 1–2 days by 2024–2025 — the fastest endpoint TAT of any laboratory examined. This crisis-and-recovery pattern, combined with a documented geographic data anomaly (a facility explicitly named for Abakaliki, Ebonyi State, source-recorded under Rivers State), and the complete absence of extractable EID data, distinguish COOUTH’s profile from the other three sites.

### NIMR (South-West zone)

The laboratory with the strongest analytical quality indicators (97.51% result-availability, 0.24% failed-run rate, both the best of the four laboratories) but the least resolved TAT challenge: median TAT fluctuated between 12 and 27 days across seven years of data with no sustained improvement trend, despite NIMR’s foundational, two-decade history with Nigerian HIV diagnostics. The prolonged median TAT may have been due to the prolonged down time of the PCR equipment due to equipment aging before replacement in December 2024 and the US government stop work order in January 2025. NIMR was also the only laboratory where suppression was lowest among adolescents/young adults rather than young children, and its EID testing stream (median TAT 46 days) exceeded the WHO 4-week benchmark by the widest margin of the three EID-reporting sites.

### FMCJAL (North-East zone)

The laboratory with the longest and most persistently volatile TAT (median 20–22 days throughout, with individual months exceeding 60 days), plausibly compounded by this catchment’s documented conflict-related infrastructural disruption [12] and the damage of the laboratory by fire in April 2023 that severely damaged the laboratory and disrupted critical molecular diagnostic services, particularly HIV viral load (VL) and early infant diagnosis (EID) testing, until September 2024. FMCJAL’s EID testing stream showed the most severe cascade gap of any laboratory examined: only 35.07% of EID samples carried any documented result, versus 86.73–92.04% at the other two EID-reporting sites — identifying EID data capture as this network’s single most urgent, actionable priority.

## Results: Early Infant Diagnosis (EID) Testing Comparison

EID datasets available for UUTH (2,815 records, January 2021–March 2023), NIMR (7,899 records, January 2018– October 2021), and FMCJAL (673 records, predominantly 2022) were analysed (Table 5).

**Table 5.**
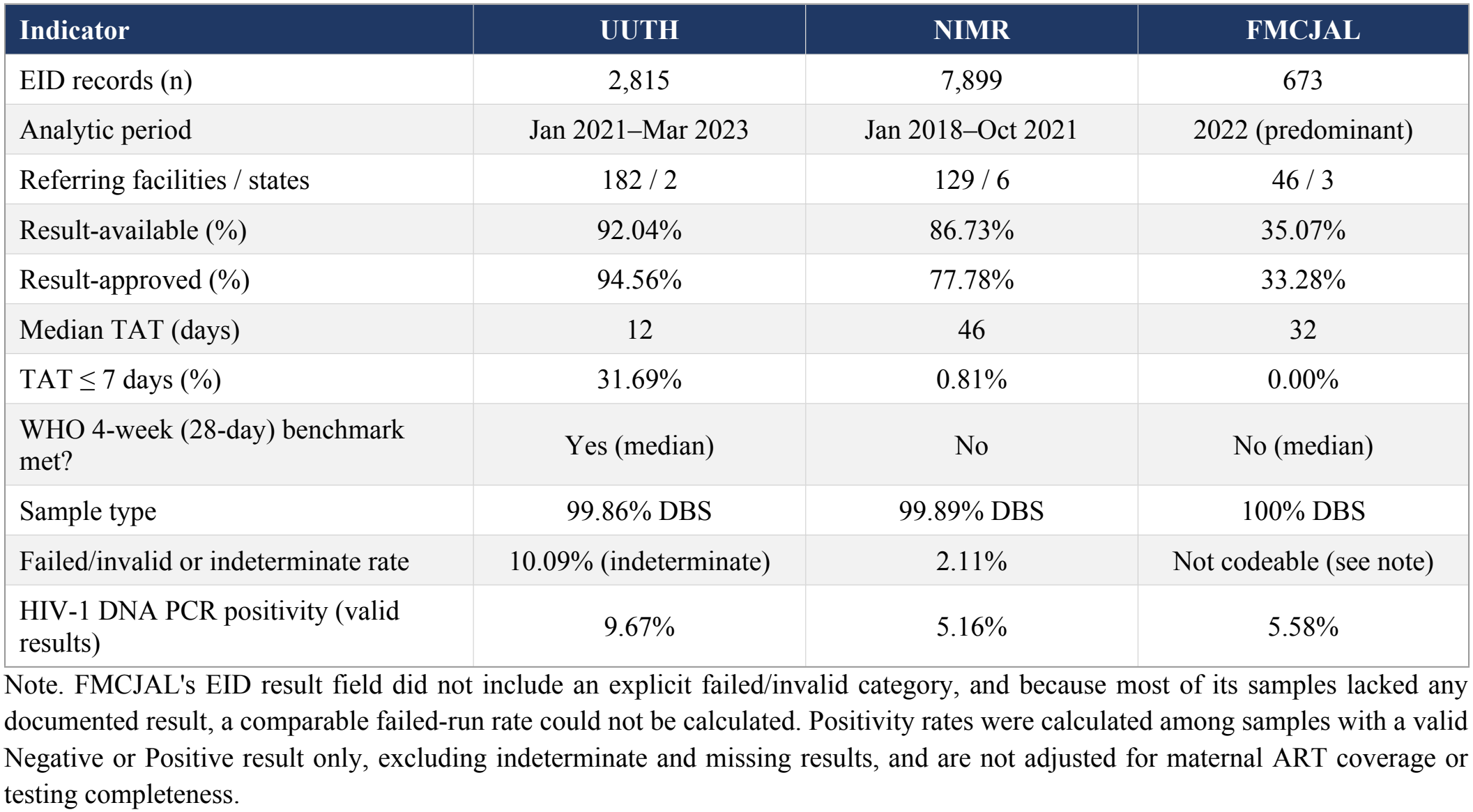
Early infant diagnosis (EID) testing performance comparison across three Nigerian HIV reference laboratories.

The analysed showed UUTH’s EID service as having the fastest TAT (median 12 days, comfortably within the WHO 4-week benchmark) with strong cascade completion (92.04% result-availability) and the highest HIV-1 DNA PCR positivity of the three sites (9.67%). The facility also showed severe indeterminate-result quality event in January–February 2022 (58.7% and 55.9% of that period’s samples, respectively, versus a typical 0–5% baseline). NIMR’s EID service, despite the laboratory’s two-decade history with Nigerian infant HIV diagnostics, showed the longest median TAT of the three sites (46 days, more than six times the WHO benchmark) alongside comparatively strong cascade completion (86.73%). FMCJAL’s EID service showed the most severe cascade gap by a wide margin: fewer than 36% of samples carried any documented result at all, an order-of-magnitude difference from the other two sites’ cascade completion.

## Performance Summary

Table 6 showed the key consolidated comparative performance indicators. No single laboratory led on all dimensions: UUTH combined the fastest TAT and highest suppression with the highest failed-run rate; NIMR combined the strongest cascade completion and lowest failed-run rate with the slowest, most volatile TAT; COOUTH and FMCJAL occupied intermediate positions on most indicators, distinguished chiefly by COOUTH’s dramatic crisis-recovery trajectory versus FMCJAL’s persistent, unresolved TAT challenge.

**Table 6.** Overall performance summary and relative ranking across four Nigerian HIV reference laboratories, 2019– 2025.

| **Indicator** | **UUTH** | **COOUTH** | **NIMR** | **FMCJAL** | **Best-performing site** |
|---|---|---|---|---|---|
| Median VL TAT (days) | 6 | 7 | 18 | 21 | UUTH |
| VL suppression rate | 95.48% | 93.77% | 92.11% | 91.37% | UUTH |
| Result-availability rate | 93.09% | 89.99% | 97.51% | 91.37% | NIMR |
| Failed/invalid run rate | 8.08% | 6.77% | 0.24% | 3.92% | NIMR |
| Meets UNAIDS 95% suppression target | Yes | No | No | No | UUTH |
| EID median TAT (of 3 reporting sites) | 12 days | N/A | 46 days | 32 days | UUTH |
| EID result-availability (of 3 reporting sites) | 92.04% | N/A | 86.73% | 35.07% | UUTH |
| Sustained multi-year TAT improvement | Yes | Yes (after 2022 crisis) | No | No | UUTH / COOUTH |

Note. “Best-performing site” reflects the single indicator value shown in each row only, and does not represent an overall composite ranking; see Discussion for a fuller synthesis acknowledging trade-offs between indicators (e.g., NIMR's low failed-run rate alongside its long TAT).

## Discussion

This multi-centre comparison of HIV VL and EID testing performance across four Nigerian reference laboratories — spanning the South-South, South-East, South-West, and North-East geopolitical zones — provided, the first harmonized, cross-site analysis of this kind for the decentralized HIV testing network in Nigeria. Three findings merit particular emphasis: turnaround time, not assay quality, was the principal axis of cross-site performance variation, with more than a three-fold gap between the fastest and slowest networks; the apparent inverse relationship between TAT and failed-run rate suggests a possible speed-versus-repeat-testing trade-off that individual site-level analyses could not reveal in isolation; and each network’s distinctive combination of strengths and vulnerabilities — invisible in national aggregate reporting — points toward the need for site-specific, rather than uniform national, quality-improvement strategies.

### Turnaround Time as the Principal Axis of Variation

The finding that median VL TAT ranged from 6 days (UUTH) to 21 days (FMCJAL) — all four networks operating under the same national guidelines, the same WHO-recommended suppression threshold [2], and broadly comparable PCR testing platforms — was the clearest evidence from this analysis that national-level HIV testing quality benchmarks can mask substantial site-level heterogeneity. A national assessment of Nigerian HIV testing services found that only 4.1% of HIV-exposed infants received EID results within the appropriate national timeframe [10]; the present analyses showed that this national figure obscures a wide range of underlying site performance, from UUTH’s EID TAT-within-7-days rate of 31.69% (well above the implied national average) to FMCJAL’s 0.00%. This heterogeneity has direct implications for how national HIV programme managers interpret and act on aggregate quality indicators: a national TAT figure that appears merely “suboptimal” may in fact combine several well-performing networks with one or more severely underperforming networks whose specific, addressable problems would otherwise remain invisible.

The observed TAT differences plausibly reflect a combination of factors not fully captured in routine LIMS data: transport infrastructure and distance (FMCJAL and NIMR both serve wide, multi-state catchments, though with very different results, suggesting catchment breadth alone does not determine TAT); local security and conflict context (FMCJAL’s persistently elevated TAT is consistent with documented Boko Haram-related infrastructural disruption in its North-East catchment [12]); and, plausibly, differences in staffing, equipment maintenance, and batching practices that this analysis could not directly measure. This pattern of substantial, multi-factorial TAT variation is consistent with the broader regional literature: a CDC-led evaluation found that electronic health information exchange significantly improved the completeness and validity of Nigerian VL TAT data [13]; a nationwide evaluation of a remote sample-login platform across 17 USAID-supported Nigerian states similarly linked electronic sample tracking to measurable TAT reductions [14]; and comparative work from Malawi and Tanzania has independently shown that specimen origin, sample type, and the specific testing laboratory used are all significant, independent predictors of VL turnaround time [15,16]. The contrast between COOUTH’s dramatic crisis-and-recovery trajectory (49-day median TAT in 2022, falling to 1 day by 2025) and NIMR’s persistent, unresolved volatility (fluctuating between 12 and 27 days across seven years with no comparable recovery) is particularly instructive: it demonstrates that severe TAT problems are not necessarily permanent, but also that a mature, well-resourced reference laboratory (NIMR, with a testing history dating to at least 2007 [17]) does not automatically achieve sustained TAT improvement without a comparable step-change intervention.

### A Possible Speed-Quality Trade-Off

The near-perfect inverse ranking between TAT and failed-run rate across the four sites — UUTH fastest but with the highest failed-run rate (8.08%); NIMR slowest but with the lowest failed-run rate (0.24%) — is a pattern that only becomes visible through direct cross-site comparison and was not apparent from any single site’s individual analysis. Two non-exclusive explanations are plausible. First, more conservative or thorough quality-control practices (repeating any borderline or ambiguous run rather than releasing a result) would both increase the failed-run rate and increase average TAT, meaning NIMR’s low failed-run rate might not indicate superior first-pass assay quality but rather less frequent re-testing of borderline results — a hypothesis this analysis cannot confirm without access to each laboratory’s internal quality-control criteria. Second, and not mutually exclusive, faster networks may process samples in smaller, more frequent batches (reducing TAT but potentially increasing exposure to batch-level failures), while slower networks may batch more conservatively. Distinguishing between these explanations and determining whether either laboratory’s approach yields better final-result accuracy, would require prospective data beyond the scope of this retrospective LIMS analysis, and is identified as a priority for future collaborative research between these laboratories.

### HIV Viral Suppression: A Narrower, but Still Meaningful, Gap

Viral suppression varied less dramatically than TAT across sites (91.37–95.48%, a 4.1-percentage-point range, versus TAT’s more-than-three-fold range), but the gap to the UNAIDS 95% target was nonetheless clinically meaningful at three of four sites. At UUTH and COOUTH, suppression was lowest among children aged 0–14 years (93.40% and 92.04% respectively), consistent with the widely documented pediatric HIV suppression gap in the regional literature [18]. This narrower relative variation in suppression, compared with the wide TAT variation, may indicate that once a sample is successfully tested, the underlying determinants of viral suppression (treatment adherence, regimen effectiveness, clinical management) are somewhat less sensitive to which specific reference laboratory processes the sample than pre-analytical and logistical factors are — consistent with a large Nigerian cross-sectional analysis that found non-suppression to be more strongly associated with demographic and facility-level (i.e., treatment-site) factors than with laboratory-level factors specifically [11]. The cross-site heterogeneity in which age group showed the lowest suppression (young children at UUTH/COOUTH; adolescents/young adults at NIMR; both groups jointly at FMCJAL) reinforces that pediatric and adolescent HIV programming cannot rely on a single national assumption about which age band is highest-risk, and should instead be informed by site- or region-specific age-stratified surveillance, consistent with calls in the broader literature for differentiated, age-specific service delivery [18].

### Early Infant Diagnosis: The Widest Cross-Site Gap of All

EID testing showed the most extreme cross-site divergence identified in this analysis: result availability ranged from 35.07% (FMCJAL) to 92.04% (UUTH), and median TAT from 12 days (UUTH, within the WHO benchmark) to 46 days (NIMR, more than six weeks beyond it). Because timely EID result return is directly linked to early ART initiation and infant survival, this magnitude of variation — far exceeding the corresponding VL cascade gap (89.99–97.51%, a much narrower range) — represents the single most urgent finding of this comparative analysis. This is consistent with EID-specific TAT challenges documented elsewhere in the region: a chart-review study in rural Zambia found a median total TAT of 92 days from sample collection to caregiver result return, with the largest delays occurring in the result-return leg of the pathway rather than laboratory processing itself [19], suggesting that post-analytical, result-dispatch processes, not only laboratory throughput, deserve scrutiny at the slower-performing sites in this comparison. That NIMR, the most established of the four laboratories, showed the longest EID TAT, while FMCJAL, operating in a conflict-affected catchment, showed the most severe cascade breakdown, together suggest that EID-specific challenges are not simply a function of laboratory maturity or resource level, but may reflect EID-specific workflow, staffing, or prioritization factors distinct from those affecting VL testing at the same institutions — an important distinction for programme managers who might otherwise assume that a laboratory’s VL performance is a reliable proxy for its EID performance.

## Programmatic Implications

The findings of this multi-centre comparison translate into both cross-cutting and site-specific programmatic priorities:

- Adopt cross-site benchmarking as a routine national quality-improvement tool: The scale of TAT variation identified here (a more than three-fold gap between the fastest and slowest of just four laboratories) suggests that Nigeria’s national HIV programme would benefit from routine, standardized cross-laboratory performance dashboards, enabling underperforming laboratories to be identified and supported before problems become entrenched, and enabling high-performing laboratories (e.g., UUTH’s and COOUTH’s TAT trajectories) to be studied as potential models for others.
- Investigate the TAT-failed-run trade-off directly: Given the inverse pattern observed between TAT and failed-run rate across sites, a focused, prospective comparative study — examining quality-control criteria, batching practices, and repeat-testing thresholds at the fastest (UUTH) and slowest (NIMR) laboratories — could clarify whether this trade-off is real and, if so, whether an optimal balance point exists that other networks could adopt.
- Prioritize EID testing as a distinct improvement target, not a VL proxy: Because EID performance did not track VL performance within the same institutions (e.g., NIMR’s strong VL cascade alongside its weak EID TAT), national and site-level quality-improvement plans should assess and address EID testing performance independently of VL testing performance, with FMCJAL’s EID cascade gap (35.07% result-availability) treated as the single most urgent finding across all sites and testing streams examined.
- Support conflict-affected and high-burden-logistics laboratories with tailored interventions: FMCJAL’s persistently long TAT, plausibly compounded by North-East Nigeria’s documented insurgency-related infrastructural disruption and prolonged non-testing due to fire incident, suggests that uniform national TAT targets may be unrealistic without additional transport, staffing, or infrastructure investment specific to conflict-affected catchments.
- Reinstate functional sample-rejection capture at all four sites: The uniformly low rejection rates recorded across all four networks (0.001–0.30%), implausible relative to published African rejection literature [20], indicate a shared, cross-laboratory gap in acceptance-status workflow data capture; addressing this systematically across Nigeria’s LIMS platforms, rather than at each site individually, could yield disproportionate national-level visibility into a currently invisible quality indicator.
- Tailor pediatric/adolescent adherence support to site-specific age-risk patterns: Given that the highest-risk age group for viral non-suppression differed across sites (young children at two sites, adolescents/young adults at another, both jointly at the fourth), national differentiated service delivery guidance should explicitly allow for, and encourage, site-level age-stratified analysis rather than assuming a single national risk pattern applies uniformly.
- Institutionalize routine, harmonized, multi-site LIMS-based audit: This analysis demonstrates that linking and harmonizing routinely collected LIMS data across multiple laboratories, not only within a single laboratory, is feasible and reveals patterns (the TAT-failed-run trade-off, the EID cascade gap) invisible to any single-site analysis; establishing a recurring, standardized, multi-site reporting cycle across Nigeria’s reference laboratory network would support system-wide, evidence-based quality management.

## Limitations

Several limitations, in addition to those documented in each site’s individual analysis, apply specifically to this cross-site comparison:

- Non-random selection of sites: These four laboratories were not randomly selected from Nigeria’s full reference laboratory network, but rather represent the sites for which linked LIMS data were available for this programme of analysis; findings describe these four specific networks and should not be generalized to Nigeria’s reference laboratory network as a whole without caution.
- Heterogeneous analytic periods: The four sites’ analytic periods differ (UUTH and COOUTH from 2020, NIMR from 2019, FMCJAL from 2022), reflecting genuine differences in each site’s available data rather than a harmonized study design; cross-site comparisons of indicators that changed over time (e.g., TAT) should be interpreted with this asymmetry in mind, and Table 4’s trajectory comparisons in particular reflect different underlying time windows at each site.
- Site-specific data-quality issues carried into the comparison: Each site’s individual analysis documented specific data limitations (e.g., UUTH’s and FMCJAL’s implausibly low captured rejection rates; FMCJAL’s source-recorded geographic anomaly for Federal Medical Centre Yola; COOUTH’s single-record EID extract; NIMR’s assumed EID result-code interpretation); these limitations propagate into the cross-site comparisons presented here and are not resolved by aggregation.
- No formal adjustment for confounding between sites: Site-level differences in case-mix, facility-level distribution, sample type, and demographic profile were not statistically adjusted for in the cross-site comparisons; observed differences in TAT or suppression between sites may partly reflect these compositional differences rather than laboratory performance alone.
- EID comparison limited to three of four sites: Because COOUTH’s EID extract was insufficient for analysis, the EID comparison in this manuscript describes only three networks; the true range of EID performance across all four sites’ catchments remains unknown for COOUTH specifically.
- Retrospective, LIMS-based design: As with each constituent site-level analysis, this comparison relies on routinely collected programmatic data rather than prospectively designed research data; unmeasured factors (staffing levels, equipment downtime, specific batch or reagent issues, local security incidents) that plausibly drove observed performance differences could not be directly assessed.

## Conclusion

This first, to our knowledge, harmonized multi-centre comparison of HIV VL and EID testing performance across four Nigerian reference laboratories spanning four geopolitical zones. The study revealed that turnaround time, far more than viral suppression or assay failure rate, is the principal axis on which these laboratories diverge — a more than three-fold difference in median VL TAT, and an even wider gap in EID cascade completion, despite all four operating under a shared national programmatic and technical framework. Two of the laboratories, UUTH and COOUTH, achieved fast, or increasingly fast, turnaround alongside strong viral suppression; NIMR combined the network’s strongest analytical cascade with its most persistently unresolved TAT challenge; and FMCJAL’s performance, plausibly shaped by its conflict-affected North-East catchment, lagged on both VL turnaround time and, most acutely, EID result capture. These findings demonstrate that national HIV testing quality indicators, aggregated across a country as large and heterogeneous as Nigeria, can obscure substantial, actionable site-level variation, and that a coordinated, comparative, data-driven approach to laboratory quality improvement — of the kind demonstrated in this analysis — offers a feasible and informative complement to national-level HIV programme monitoring, with direct potential to accelerate progress toward the UNAIDS 95-95-95 targets by 2030 across Nigeria’s decentralized HIV testing network.

## Declarations

### Data availability

The de-identified aggregate datasets analyzed in this study are available from the corresponding author on reasonable request, subject to each participating institution’s data-sharing approval.

### Author contributions

UKO: Conceptualization, data curation, formal analysis and writing; JFE & TNY: Validation, Writing – review & editing; BA, OE, LB, M, BA: Writing – review & editing.

## Acknowledgments

The authors acknowledge the laboratory and health information staff of the University of Uyo Teaching Hospital, Chukwuemeka Odumegwu Ojukwu University Teaching Hospital, Nigerian Institute of Medical Research, and Federal Medical Centre Jalingo Testing Laboratories, and the referring health facilities in each network, whose routine data collection made this multi-centre analysis possible.

